# Evaluating Variations on G-Computation for Continuous Exposure Mixtures: A Simulation Study of Statistical Power

**DOI:** 10.64898/2026.12.18.26370173

**Authors:** Lucy Dolmadjian, Scott M. Bartell

## Abstract

Environmental health studies are increasingly using specialized statistical methods to estimate the joint effects of correlated environmental exposure mixtures. Quantile g-computation (Q-gcomp) is a widely used method with several advantages, but categorizes continuous exposures into quantiles, potentially discarding useful exposure information. We propose z-score-based g-computation (Z-gcomp), which preserves continuous exposure information while standardizing mixture components to a common scale. Using realistic simulated mixtures of four correlated per- and polyfluoroalkyl substances (PFAS) in serum, we compared the statistical power of continuous (C-gcomp), quantile (Q-gcomp), and z-score-based (Z-gcomp) g-computation using standard Wald tests, as well as corresponding likelihood ratio tests (LRTs), across varying exposure-response relationships, sample sizes, mixture effect sizes, and exposure-specific weight configurations. Under linear and attenuated exposure-response relationships, continuous-exposure or z-score-based LRTs (C/Z-LRT) usually provided more statistical power than the other methods, followed by Z-gcomp and Q-gcomp. Q-gcomp and Q-LRT performed better than the other methods under stepwise exposure-response relationships, and C-gcomp consistently exhibited the lowest power across all three exposure-response relationships. Both the Wald-based and LRT-based approaches produced Type I rates near the nominal 5% at sample sizes of at least 200, but Type I error rates were inflated for LRT at smaller sample sizes. The relative performance of Q-gcomp vs. Q-LRT under stepwise relationships depended on the exposure-specific weight configuration, with the latter generally exhibiting greater power in the presence of negatively weighted exposures. In a sensitivity analysis assuming equal exposure means and standard deviations, which is not realistic for serum PFAS or other common areas of application, C-gcomp exhibited improved power relative to the primary simulations. Overall, C/Z-LRT and Z-gcomp are promising alternatives to Q-gcomp, particularly under linear or attenuated exposure-response relationships, but Z-gcomp and Q-gcomp are preferable when the sample size is small, due to inflated type I error rates for the LRT-based methods. The relative performance of these methods depends on the underlying exposure-response relationship, exposure distribution, and subtle differences in the null hypothesis for the Wald tests vs. LRTs.

## Introduction

Environmental health research has increasingly focused on examining mixtures of correlated environmental exposures rather than evaluating individual exposures in isolation. ^1–4^ Newer statistical methods have been developed to estimate the joint association between multiple exposures and a health outcome while accounting for the correlation structure among the mixture components. ^1,2,5^

Keil et al. (2020) proposed quantile g-computation (Q-gcomp), a regression-based method to estimate the overall effect of an exposure mixture while allowing individual components to have different magnitudes and directions of association with the outcome, and published an R package `qgcommp` to facilitate its application. ^6^ In the Q-gcomp approach, each exposure is transformed into quantiles, and the resulting mixture effect represents the expected change in the outcome associated with simultaneously increasing all exposure mixture components by one quantile, on the model’s link-function scale. For example, to perform Q-gcomp in the logistic mixture model setting, the following regression model is fit:

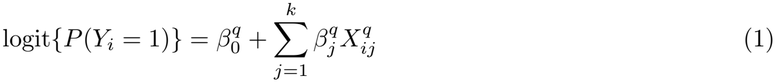

where there are *k* exposure components, and 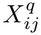 denotes the quantized version of the *j*th exposure for the *i*th individual (e.g., an integer score of 0, 1, 2, or 3 for an exposure in the 1st, 2nd, 3rd, or 4th quartile, respectively). After fitting the logistic regression model, the parameter estimates are summed to combine them into a single value 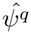, which estimates the log odds ratio for a simultaneous one quanta (e.g., one quartile) increase in each exposure component:

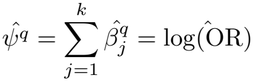

Wald confidence intervals and p-values for *ψ*^*q*^ can be obtained using the standard variance formula:

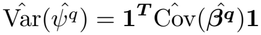

Where 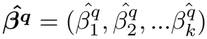, and **1** is a k-length vector of ones.

Q-gcomp is closely related to an earlier method, weighted quantile sum (WQS) regression,^7,8^ but offers greater flexibility by allowing exposure components to have effects in opposing directions, and accommodating nonlinear and nonadditive exposure effects through extensions of the basic model. An important methodological distinction is that conventional WQS employs sample splitting, in which the training subset is used to estimate exposure-specific mixture weights, typically through bootstrap resampling, while the validation subset is used to estimate and test the overall mixture effect. Although this procedure separates weight estimation from hypothesis testing, it may reduce statistical efficiency because only a portion of the data is used to estimate the overall mixture effect. In contrast, Q-gcomp does not require sample splitting and, under the linear and additive specification, estimates the overall mixture effect directly from the exposure-specific regression coefficients using the full dataset. In simulation studies, Keil et al. (2020) demonstrated that Q-gcomp exhibited greater statistical power than WQS when multiple exposures contributed positively to the outcome. Conversely, WQS demonstrated higher statistical power when only one exposure was causal, although this advantage was accompanied by biased estimates and poor confidence interval coverage. These findings suggest that differences in statistical power between exposure mixture methods depend on the underlying exposure-effect structure and methodological differences, including the directional homogeneity and the use of sample splitting.

Although quantile-based categorization facilitates interpretation of mixture effects and reduces the influence of differences in scales of individual exposures, categorizing continuous exposures into quantiles can result in loss of information about the magnitude of exposure differences. ^9–11^ In particular, individuals with substantially different exposure levels may be assigned to the same quantile category, while relatively small differences in exposure near quantile boundaries sometimes result in assignment to different categories. This discretization may reduce statistical power by discarding information about differences in exposure levels and risk within quantile categories. Keil et al. (2020) suggested that discretization might not always be necessary or desirable, noting that applying the remaining mixture analysis steps in Q-gcomp without discretization might even increase statistical power in some settings. We refer to that approach as C-gcomp. C-gcomp is easily implemented in the Q-gcomp R package by specifying the argument q=NULL, and the resulting mixture effect *ψ*^*C*^ is interpreted as the change in the outcome associated with a simultaneous one-unit increase in all exposure mixture components. However, fitting a mixture model using the raw exposure values without quantization loses the potential advantage of placing the exposure values on a common scale (e.g., quartile scores).

To address these considerations, we propose a z-score-based g-computation approach (Z-gcomp) that standardizes continuous exposures, by subtracting the respective mean of each exposure and dividing by its standard deviation, rather than categorizing exposures into quantiles. This approach is easily implemented, for example in R by using the scale() function to standardize the exposure prior to fitting the model using Q-gcomp R package functions specifying the argument q=NULL, and preserves the continuous nature of the exposure data while placing mixture components on a common scale (i.e., z-scores). ^12^ The resulting mixture effect, which we denote as *ψ*^*z*^, represents the change in the log odds of the outcome associated with a simultaneous one-standard-deviation increase in each exposure mixture component.

We use simulations to compare the statistical power of Z-gcomp with traditional Q-gcomp and C-gcomp for identifying a non-zero mixture effect *ψ*^*z*^, *ψ*^*q*^, or *ψ*^*c*^. We evaluate these approaches under linear, stepwise, and attenuated exposure-response relationships across varying sample sizes, overall mixture effect sizes, and patterns of exposure-specific effects. In addition, we evaluate the statistical power of using a likelihood ratio test (LRT) to test for exposure effects, in place of the Wald test implemented in the Q-gcomp package, for each of the three approaches (Q-gcomp, C-gcomp, and Z-gcomp).

## Methods

We conducted a simulation study to compare the statistical power of five approaches for testing the association between an exposure mixture and a binary outcome: (1) Q-gcomp, (2) Z-gcomp, (3) C-gcomp, (4) the likelihood ratio test with continuous exposure mixtures, or equivalently z-score standardized exposure mixtures (C/Z-LRT), and (5) the likelihood ratio test with quantized exposure mixtures (Q-LRT). The equivalence of C-LRT and Z-LRT follows from the invariance of the likelihood ratio test under invertible affine transformations of the predictors, which that preserves the maximized likelihoods under both the null and alternative hypotheses. ^13^A mathematical proof of this equivalence is provided in Section S2 of the Supporting Information.

The equivalence of C-LRT and Z-LRT arises because standardizing continuous exposures does not change the maximized likelihood under either the null or alternative hypothesis, resulting in identical likelihood ratio test statistics. ^13^ A mathematical proof of this equivalence is provided in Section S2 of the Supporting Information.

We evaluated the performance of these approaches under three exposure-response relationships for our data generating model: (1) linear, (2) stepwise/quantized, and (3) attenuated. For each exposure-response setting, we evaluated statistical power under varying sample sizes, varying magnitudes of the overall mixture odds ratio, and differing patterns of exposure-specific effects.

### Simulation Study Design

We considered a mixture of four per- and polyfluoroalkyl substances (PFAS), a class of synthetic chemicals that have been widely used in industrial and consumer products for decades and have raised concerns regarding their environmental persistence and potential adverse health effects. ^14–16^ The simulated mixture consists of PFOA, PFOS, PFHxS, and PFNA, represented by four continuous and positively correlated variables. Exposure concentrations were generated from a multivariate normal distribution on the log scale using prespecified means and a covariance matrix derived from summary statistics for human serum PFAS concentrations reported in a multi-site study of communities with PFAS-contaminated drinking water. ^17^ Specifically, the vector of log-transformed serum PFAS concentrations was generated from a multivariate normal distribution with prespecified means, standard deviations, and correlations estimated from the data set described by Pavuk et al. (2025):

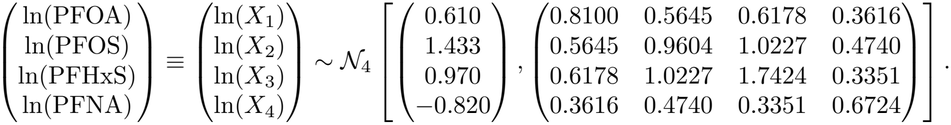

The covariance matrix was constructed as **Σ** = **DRD**, where **D** = diag(0.90, 0.98, 1.32, 0.82) contains the prespecified standard deviations and **R** is the prespecified correlation matrix. The simulated log-transformed concentrations were subsequently exponentiated to obtain serum PFAS concentrations on the original scale in ng/mL. To reduce the magnitude of the exposure–outcome associations and mitigate numerical instability associated with extreme exposure values, each serum PFAS concentration was divided by 10 before generating the binary outcome.

We considered five prespecified weight structures representing different patterns of exposure contributions, with the constraint that the weights sum to one (Table 1). We also considered three prespecified true overall mixture effect sizes—small, medium, and large—to evaluate statistical power across varying magnitudes of association. In addition, we considered a null effect size to assess the Type I error rate of each statistical method. Under the null, the three assumed exposure-response relationships reduce to an equivalent intercept-only model.

**Table 1:** Effect weight structures considered in the simulation study.

| **Weight scenario** | *w*<sub>1</sub> | *w*<sub>2</sub> | *w*<sub>3</sub> | *w*<sub>4</sub> |
|---|---|---|---|---|
| Equal (equal contributions) | 0.25 | 0.25 | 0.25 | 0.25 |
| One dominant (one exposure dominates) | 0.70 | 0.10 | 0.10 | 0.10 |
| One negative (one exposure has an opposing effect) | 0.50 | 0.50 | 0.50 | -0.50 |
| Two negative (two exposures have opposing effects) | 0.70 | 0.70 | -0.20 | -0.20 |
| Two zero (two exposures have no contribution) | 0 | 0 | 0.50 | 0.50 |

We conducted 1,000 Monte Carlo simulations for each combination of prespecified sample sizes (ranging from 50 to 51,200), non-null overall mixture effect size, and weight scenario, as well as for each sample size under the null effect scenario. Statistical power and Type I error rates were estimated for each of the statistical methods (Q-gcomp, Z-gcomp, and C-gcomp) using both LRT and Wald tests, as applicable. Statistical power results are presented in panel plots stratified by weight scenario and overall mixture effect size. Additionally, we present a plot of the empirical Type I error rates as a function of sample size for each statistical testing approach.

All simulations were conducted in R version 4.5.2.

### Linear Exposure-Response Relationship

In the first simulation study setting, we generated binary disease outcomes according to a logistic regression model with a linear exposure-response relationship:

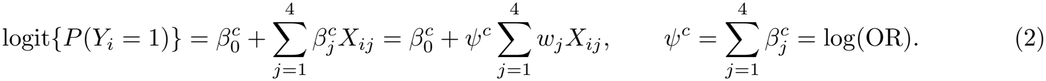

where *X*_*ij*_ denotes the continuous concentration of the *j*th PFAS exposure for individual *i*, and *ψ*^*c*^ represents the change in log odds associated with a simultaneous 1 ng/mL increase in all four PFAS exposures. The intercept, *β*_0_, was selected to achieve an outcome prevalence of 10% when all PFAS concentrations were set equal to zero, and *ψ*^*c*^ was set to ln(1.15), ln(1.3), and ln(1.5) for the small, medium, and large effect size scenarios, respectively—corresponding to ORs of 1.15, 1.3, and 1.5 per 1 ng/mL increase in each PFAS serum concentration. This linear exposure-response model corresponds to the assumptions underlying C-gcomp and C-LRT.

We additionally conducted a sensitivity analysis under the linear exposure-response relationship in which all four PFAS exposures were assigned equal means and equal standard deviations, while preserving the correlation structure used in the primary simulations. The simulation settings and corresponding results for this sensitivity analysis are provided in Section 1 of the Supporting Information.

### Stepwise By Quartile Exposure-Response Relationship

In the second simulation study setting, we generated binary disease outcomes using a stepwise exposure-response relationship, rather than a linear one:

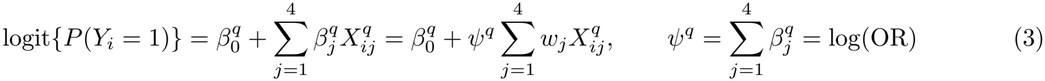

where 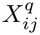 denotes the quantized version of the *j*th PFAS exposure for the *i*th individual. Specifically, 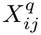 takes values of 0, 1, 2, or 3, corresponding to whether the exposure concentration *X*_*ij*_ falls within the 0–25th, 25–50th, 50–75th, or 75–100th percentile of the exposure distribution, respectively. The overall mixture effect, *ψ*^*q*^, represents the change in the log odds of the outcome associated with a simultaneous one-quartile-category increase in all four serum PFAS concentrations. Thus, exp(*ψ*^*q*^) represents the corresponding overall mixture odds ratio. *ψ*^*q*^ was set to 0.2382, 0.4472, and 0.6911 for the small, medium, and large effect size scenarios, respectively—equivalent to ORs of 1.269, 1.564, and 1.996 per quartile increase in every serum PFAS concentration. These values of *ψ*^*q*^ were chosen to provide roughly similar increases in risk as the values selected for *ψ*^*c*^. This stepwise exposure-response model corresponds to the assumptions underlying Q-gcomp and Q-LRT.

We selected the intercept, 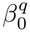, to specify the baseline disease prevalence that accounts for the elevated disease risk among individuals in the first quartile with nonzero PFAS concentrations, with the assumed prevalence varying according to the prespecified overall effect size. Specifically, we assumed disease prevalences of 10.9%, 11.7%, and 12.9% for the small, medium, and large effect size scenarios, respectively. These values were selected by examining the exposure-response curves to identify parameters that yielded disease risks roughly comparable to those under the linear and attenuated exposure-response models at the mean sum of serum PFAS concentrations (Figure 1).

**Figure 1:**
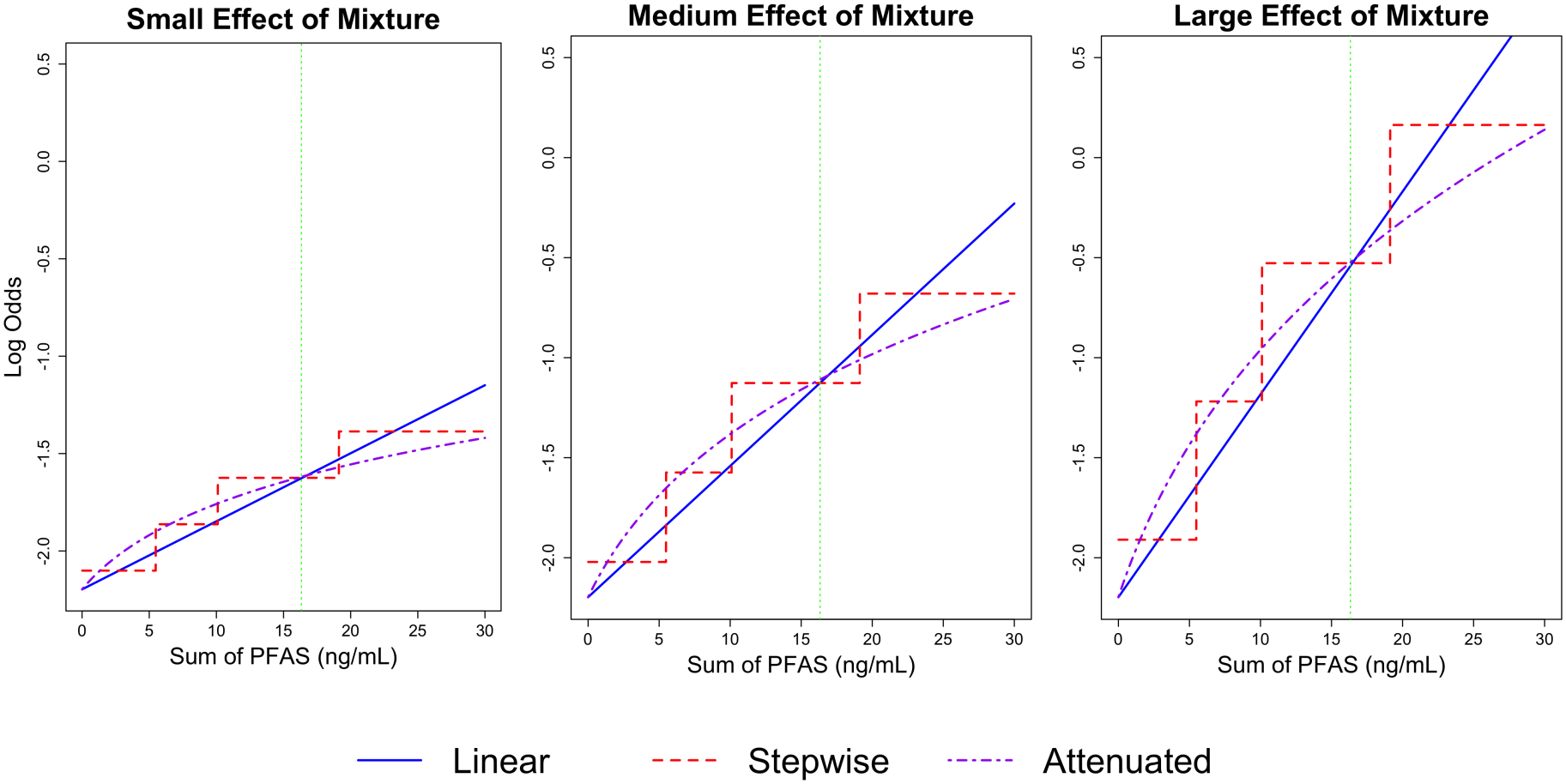
Exposure-response curve assuming equal proportions of each PFAS chemical in the mixture and equal weights for the 4 PFAS chemicals, under each exposure-response relationship. The mean sum of serum PFAS concentrations is shown as a vertical dotted green line

### Attenuated Exposure-Response Relationship

In the third simulation study setting, we generated the binary disease outcome based on an extension of the nonlinear power model described by Stayner et al. (2003), ^18^ which characterizes an attenuated exposure/response relationship commonly observed in environmental and occupational epidemiology studies:

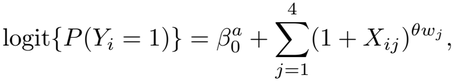

where *θ* is a scaling parameter that controls the magnitude and shape of the exposure-response relationship, and *w*_*j*_ denotes the prespecified “weight” for the *j*th PFAS exposure. Unlike the linear and stepwise models, in which *w*_*j*_ determines the relative contribution of each exposure to the overall mixture effect, the weights in the attenuated model enter as exponents and influence the curvature and rate of change of each exposure-specific response function. Consequently, the weights do not represent fixed proportional contributions to an overall mixture effect, as their influence depends on the exposure concentration. Similarly, negative weight configurations have a different interpretation in the attenuated model, as negative weights produce decreasing nonlinear exposure-response functions rather than the constant negative exposure-specific coefficients specified in the linear and stepwise models. This attenuated exposure-response model is not consistent with the underlying assumptions of any of the methods evaluated here.

To maintain consistency with the 10% baseline disease prevalence specified in the linear setting, we set the intercept to 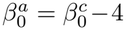. We selected the values of *θ* to produce exposure-response curves that intersected approximately at the mean sum of serum PFAS concentrations for the corresponding effect size in the linear and stepwise models (Figure 1). The resulting values of *θ* were 0.332, 0.592, and 0.860 for the small, medium, and large effect sizes, respectively.

## Results

### Linear Exposure-Response Relationship

Under the linear exposure-response relationship (Figure 2), statistical power increased with increasing sample size and overall mixture effect size across all five statistical approaches and weight scenarios. The C/Z-LRT consistently exhibited the highest or comparable statistical power across all simulation scenarios, with its advantage over the other approaches most pronounced at smaller sample sizes and smaller overall mixture effect sizes. Among the Wald test-based approaches, Z-gcomp generally exhibited greater statistical power than Q-gcomp, with the exception of the two-negative-weights scenario, in which Q-gcomp exhibited greater power. Q-LRT generally exhibited lower statistical power than C/Z-LRT and Z-gcomp, although it outperformed Z-gcomp in the two-negative-weights scenario at several sample sizes.

**Figure 2:**
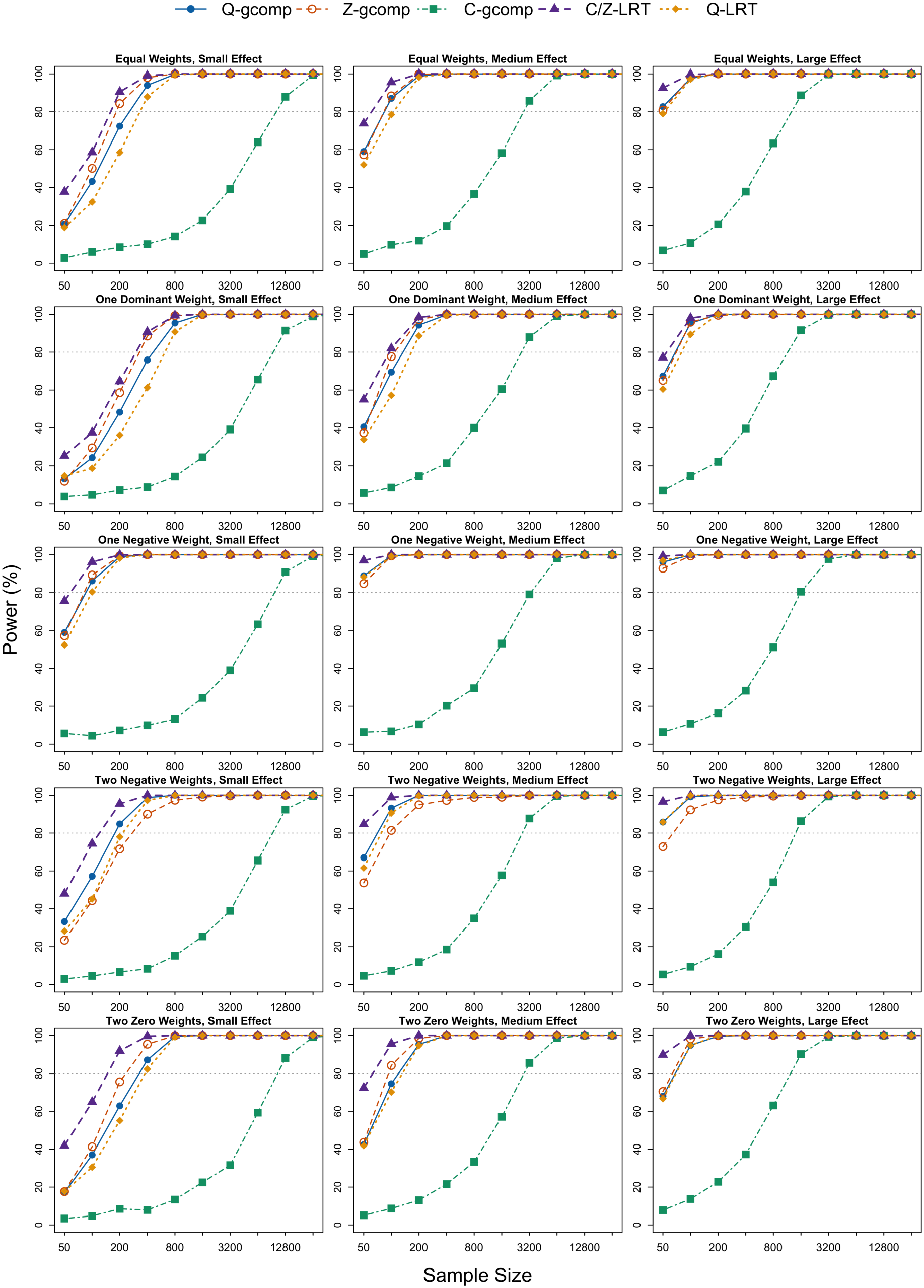
Statistical power of mixture methods across sample sizes, mixture weight configurations, and effect sizes assuming a linear exposure-response relationship.

C-gcomp consistently exhibited substantially lower statistical power than the other four approaches, requiring considerably larger sample sizes to achieve 80% power across all weight scenarios and overall mixture effect sizes. Differences in statistical power among Q-gcomp, Z-gcomp, C/Z-LRT, and Q-LRT diminished with increasing sample size and overall mixture effect size, with all four approaches eventually achieving approximately 100% power for *N* ≥ 800.

### Stepwise Exposure-Response Relationship

Under the stepwise exposure-response relationship (Figure 3), Q-gcomp and Q-LRT generally exhibited the highest statistical power across the weight scenarios and overall mixture effect sizes. Q-gcomp exhibited greater statistical power than Q-LRT under the equal-weights, one-dominant-weight, and two-zero-weights scenarios, whereas Q-LRT generally exhibited greater statistical power under the one-negative-weight and two-negative-weights scenarios. Among the approaches that modeled exposures continuously, Z-gcomp and C/Z-LRT exhibited comparable statistical power under the equal-weights, one-dominant-weight, and two-zero-weights scenarios. However, C/Z-LRT generally outperformed Z-gcomp under the negative-weight scenarios, with differences most pronounced under the one-negative-weight scenario.

**Figure 3:**
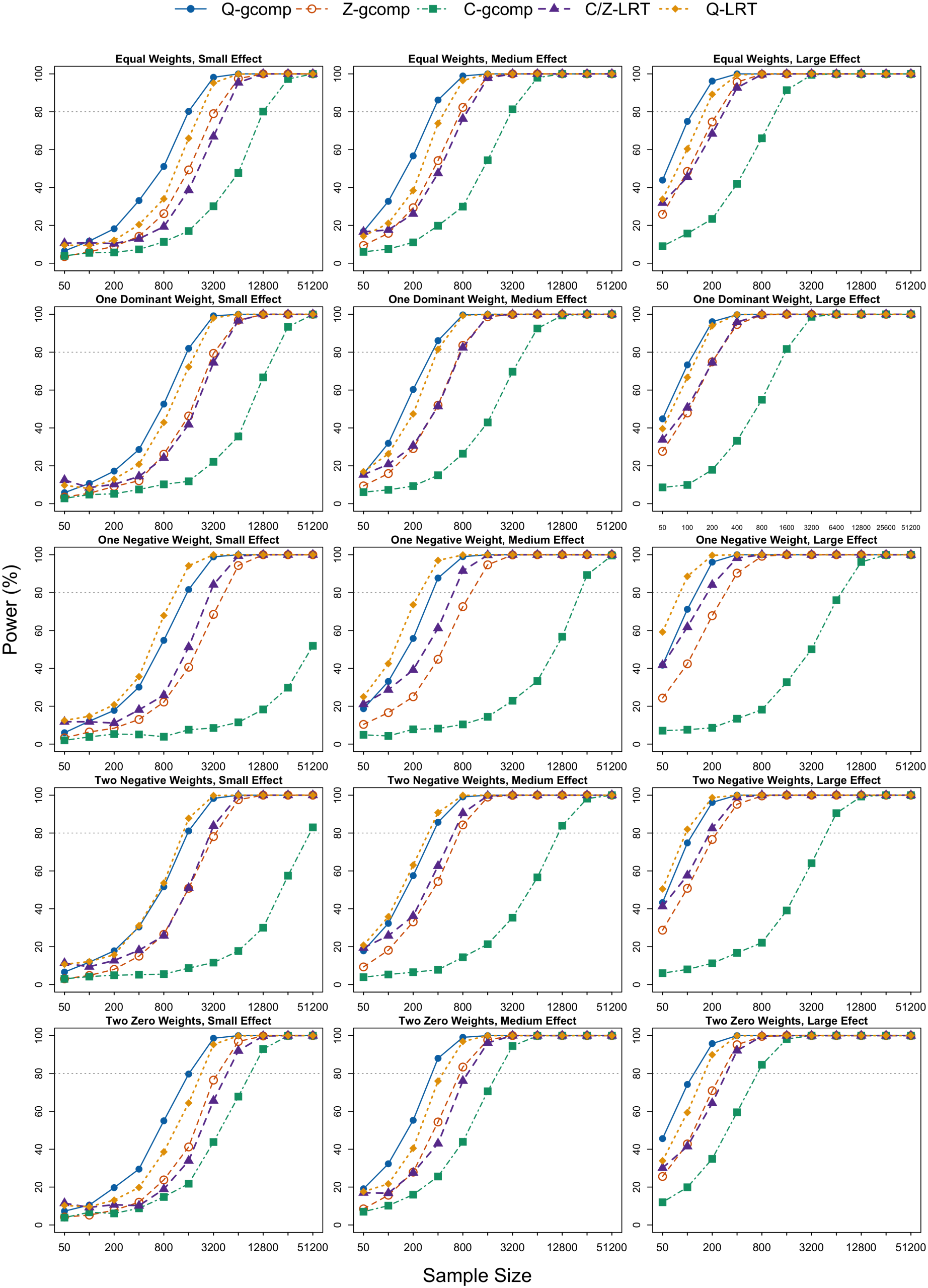
Statistical power of mixture methods across sample sizes, mixture weight configurations, and effect sizes assuming a stepwise exposure-response relationship.

Consistent with the findings under the linear exposure-response relationship, C-gcomp exhibited substantially lower statistical power than the other four approaches across all weight scenarios and overall mixture effect sizes. Notably, under the one-negative-weight scenario with a small overall mixture effect size, C-gcomp failed to achieve 80% statistical power even at the largest sample size evaluated (N = 51,200). Differences in statistical power among Q-gcomp, Q-LRT, Z-gcomp, and C/Z-LRT diminished with increasing sample size and overall mixture effect size, with all four approaches eventually achieving approximately 100% power.

In contrast to the findings under the linear exposure-response relationship, the quantile-based approaches generally exhibited greater statistical power than their continuous counterparts under the stepwise exposure-response relationship.

### Attenuated Exposure-Response Relationship

Under the attenuated exposure-response relationship (Figure X), Q-gcomp, Z-gcomp, and C/Z-LRT generally exhibited comparable statistical power across the weight scenarios and overall mixture effect sizes. Z-gcomp exhibited slightly greater statistical power than Q-gcomp and C/Z-LRT at intermediate sample sizes under the equal-weights scenario, whereas C/Z-LRT generally exhibited greater statistical power under the one-negative-weight and two-negative-weights scenarios. Q-LRT generally exhibited lower statistical power than Q-gcomp, Z-gcomp, and C/Z-LRT, with differences diminishing as sample size increased.

Consistent with the findings under the linear and stepwise exposure-response relationships, C-gcomp exhibited substantially lower statistical power than the other four approaches across all weight scenarios and overall mixture effect sizes. C-gcomp failed to achieve 80% statistical power in most simulation scenarios, even at the largest sample sizes evaluated. Furthermore, considerably larger sample sizes were generally required to achieve 80% statistical power under the attenuated exposure-response relationship than under the linear and stepwise exposure-response relationships.

### Type I Error Rate

Figure 5 presents the empirical Type I error rates for each statistical method across varying sample sizes, estimated as the proportion of 1,000 Monte Carlo simulations in which the null hypothesis was true in the data generating model, but rejected for some of the simulated data sets at the nominal significance level of 0.05. Under the null, the three assumed exposure-response models (linear, stepwise, and attenuated) reduce to an equivalent intercept-only model, with the intercepts specified to yield the same outcome prevalence. Consequently, the Type I error rate results are applicable to all three exposure-response relationships and are presented in a single figure.

**Figure 4:**
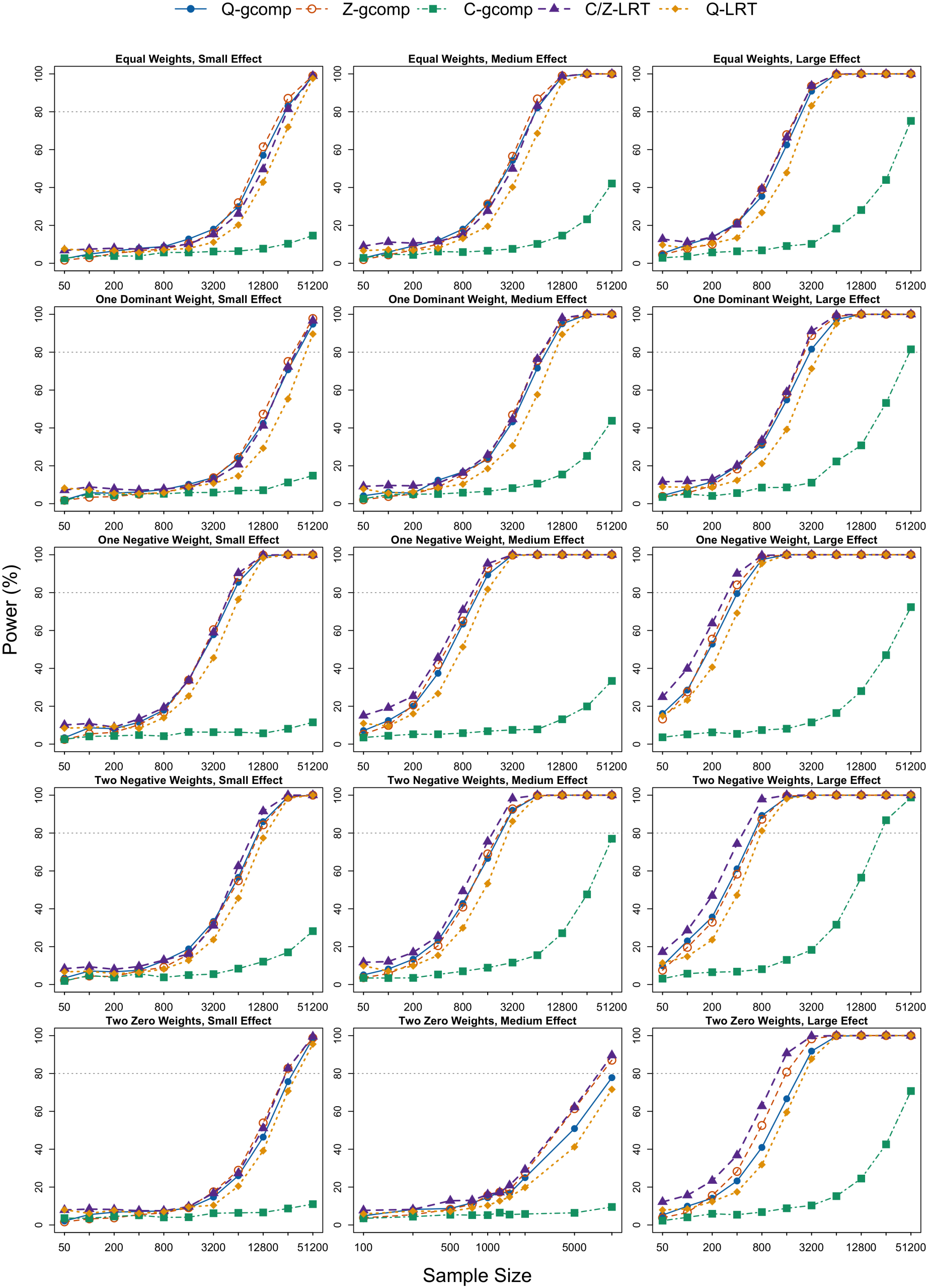
Statistical power of mixture methods across sample size and effect sizes assuming an attenuated exposure-response relationship.

**Figure 5:**
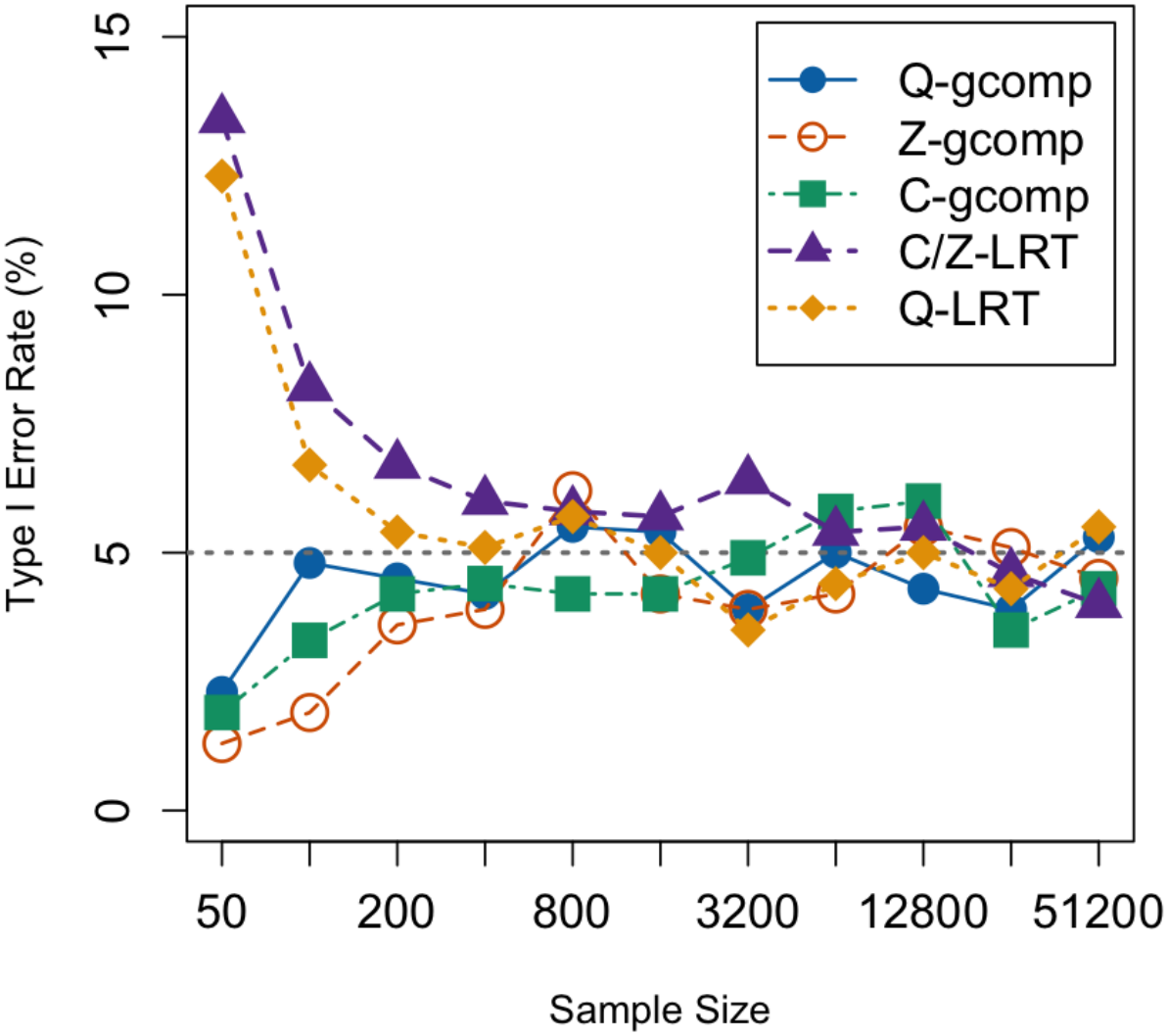
Empirical Type I error rates across sample sizes for the five statistical testing approaches under the null effect scenario. The horizontal dashed line represents the nominal Type I error rate of 5%. Results are applicable to all three assumed exposure-response relationships (linear, stepwise, and attenuated).

At smaller sample sizes, both C/Z-LRT and Q-LRT exhibited inflated Type I error rates, with rates of approximately 13.5% and 12.3%, respectively, at a sample size of 50. In contrast, the Wald-based tests for Q-gcomp, Z-gcomp, and C-gcomp exhibited conservative Type I error rates at smaller sample sizes. As the sample size increased, the empirical Type I error rates for all five testing approaches generally approached the nominal significance level of 5

## Discussion

In this simulation study, we compared the statistical power of Z-gcomp with Q-gcomp and other mixture analysis approaches to evaluate the joint effects of correlated environmental exposures under different exposure-response relationships. Overall, Z-gcomp and C/Z-LRT demonstrated statistical power comparable or better than that of Q-gcompacross most simulation scenarios, even though the standardization assumptions did not exactly match any of the simulation settings. Under the linear exposure-response relationship, Z-gcomp and C/Z-LRT generally outperformed Q-gcomp and Q-LRT, whereas Q-gcomp and Q-LRT exhibited the highest power under the stepwise exposure-response relationship. Under the attenuated relationship, Z-gcomp and Q-gcomp demonstrated comparable statistical power. These findings suggest that Z-gcomp and C/Z-LRT are promising alternatives to quantile-based approaches for environmental mixture analyses, particularly when the underlying exposure-response relationship is approximately linear. By retaining continuous exposure information, Z-gcomp and C/Z-LRT avoid the loss of information associated with categorizing exposures into quantiles, while still allowing individual mixture components to have associations in opposing directions and focusing statistical testing on a single parameter that reflects the combined effect of the mixture, as in the Q-gcomp method.

Although quantile-based approaches provide a convenient framework for modeling exposure mixtures, categorization may inadequately represent smoothly varying exposure-response relationships. In particular, quantizing continuous exposures produces a stepwise representation of the exposure-response function, which may not adequately capture the underlying relationship when the true response varies continuously with exposure concentration, as might be expected for most biological responses. Consequently, the relative performance of Z-gcomp, Q-gcomp, and C/Z-LRT depend on how well their respective exposure representations approximate the underlying exposure-response relationship. Application of standardization instead of quantization may be particularly valuable when the true exposure-response function is continuous, which is likely to be true in most cases, rather than stepwise. Q-gcomp’s assumption that the exposure-response function is stepwise is a convenient simplifying assumption that is commonly employed in environmental epidemiology, but it is less realistic than the continuous exposure-response functions. ^18–20^ However, the assumption of a strictly linear relationship between exposure and the log odds of any particular health outcome underlying C-gcomp and Z-gcomp is also questionable, given that attenuation of the exposure-response function at higher exposures has frequently reported in epidemiological studies, including for serum PFAS concentrations. ^18,21,22^ And in both the Q-gcomp and Z-gcomp models, the risk of the health outcome is assumed to be dependent on the distribution of exposures across individuals, violating the usual premise that any individual’s biological response to a chemical exposure is independent of the degree of exposure experienced by other individuals. In short, none of the statistical methods evaluated here rely on models that are likely to be correctly specified, but some may be useful nonetheless.

An important consideration when comparing mixture methods is the distinction between Wald and likelihood ratio testing (LRT) procedures. Although both approaches can be used to evaluate hypotheses concerning exposure mixtures, their statistical power depends on the specific null hypothesis being tested and the properties of the corresponding test statistics, particularly under finite-sample conditions.^23,24^ Consequently, comparisons between Wald tests implemented in the qgcomp package and LRT-based approaches may reflect differences in both the exact null hypothesis specification and the mathematical hypothesis-testing procedure. In the standard additive Q-gcomp framework and the qgcomp R package, the overall mixture effect is evaluated using a Wald test of the estimated mixture effect, 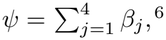, ^6^ corresponding to the null hypothesis

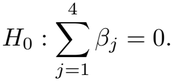

In contrast, the LRT considered in this study evaluates the joint null hypothesis that all exposure-specific regression coefficients are equal to zero:

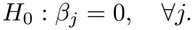

The null hypothesis for the gcomp Wald test is always true when the LRT null hypothesis is true, but there are many cases that satisfy the former but not the latter. For example, *β*_1_ = *β*_2_ = 0.3 and *β*_3_ = *β*_4_ = −0.3 produces 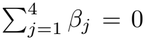, and therefore satisfies the Wald test null hypothesis, but not the LRT joint null hypothesis that there is no effect of any of the individual exposure components. In general, one might expect the sharper null hypothesis of the LRT to produce higher power than the gcomp Wald test, since it results in a larger alternative parameter space. That being said, there are other differences in the LRT and Walt test structures that affect their power. And arguably, the first null hypothesis 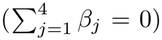 is more relevant when the scientific question pertains to the overall effect of the mixture, whereas the second null hypothesis (*β*_*j*_ = 0, ∀*j*) is more relevant when the scientific question is whether any *component* of the mixture affects the outcome.

In our simulations, C/Z-LRT, which uses a likelihood ratio test, consistently demonstrated substantially higher statistical power than C-gcomp, which relies on a Wald test, but at a cost of inflated type I error rates at the smallest sample sizes examined. These findings highlight the importance of both the choice of hypothesis-testing procedure and the specification of the null hypothesis when evaluating the statistical power of continuous exposure mixture methods.

Although LRT-based approaches generally demonstrated high statistical power, we observed inflated Type I error rates for these approaches at smaller sample sizes. This finding is consistent with previous studies demonstrating that the asymptotic chi-squared approximation to the null distribution of the likelihood ratio statistic in logistic regression may be inadequate at small sample sizes, particularly when the outcome prevalence is low. ^25,26^ Consequently, comparisons of statistical power at smaller sample sizes should be interpreted with caution, as the apparent power advantage of LRT-based approaches may be partially attributable to inflated Type I error rates.

In a sensitivity analysis provided in Section 1 of the Supplemental Information, we evaluated a simplified but unrealistic scenario in which all exposures were assigned equal means and equal standard deviations. Under this setting, the statistical power of Wald-based C-gcomp improved substantially compared to the primary simulations using more realistic patterns of serum PFAS exposures, yielding comparable power to that of C/Z-LRT in several scenarios (Figure S1). This pattern indicates clearly that the relative performance of Wald- and LRT-based approaches depends on the distributional characteristics of the individual exposures, particulary for C-gcomp. However, because the equal-mean, equal-standard-deviation assumptions do not reflect the PFAS components considered in this study, these findings should be interpreted as a sensitivity analysis to facilitate better understanding of the results, rather than evidence that the two approaches will generally achieve comparable power. In most environmental epidemiology mixture analyses, whether for serum PFAS or for other contaminants, mixture components will generally have different standard deviations. This suggests that C-gcomp using the default Wald test may not be generally suitable for environmental epidemiology. In contrast, Z-gcomp and Q-gcomp using the default Wald test generally performed well for realistic PFAS component concentrations under a variety of effect weight structures, probably because they both rescale the component mixtures prior to fitting the regression model.

Although LRTs often yielded higher statistical power than the corresponding Wald tests, LRTs are not currently implemented directly within the `qgcomp` package. LRTs can be readily performed for logistic mixure models using the `glm()` and `anova()` functions in R; code is provided in the supporting information. Researchers applying Q-LRT, Z-LRT, or C-LRT may nevertheless find it useful to report estimates of the overall mixture effect 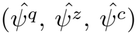 and exposure-specific mixture weights obtained from the `qgcomp` package alongside LRT-derived p-values. The estimated mixture effect and weights provide information about the magnitude and direction of the overall mixture association and the relative contributions of individual exposures under the specified model, whereas the LRT evaluates the joint null hypothesis that all exposure-specific regression coefficients are equal to zero. Together, these approaches provide complementary information about the association between exposure mixtures and the outcome.

Our simulations focused on comparing the statistical power of the evaluated methods under both correctly specified and misspecified exposure-response models, but did not assess the bias or confidence interval coverage for the estimated overall mixture effects (*ψ*), or the effects of exposure measurement error or confounding on the results. Although it is well established that logistic regression produces asymptotically unbiased parameter estimates when the model is correctly specified and other regularity conditions hold, and therefore the sum of those parameter estimates *ψ*^*z*^, *ψ*^*c*^, or *ψ*^*q*^ is also asymptotically unbiased under those same conditions, ^13,27,28^ the performance of these methods in estimating the mixture effect when measurement error and confounding are present are unclear. Additionally, logistic regression warning messages indicating fitted probabilities numerically equal to zero or one were generally most frequent at the smallest sample sizes, affecting up to approximately 8% of simulation iterations, and suggesting potential numerical instability in parameter estimation at low sample sizes.

Future research should evaluate these statistical properties alongside power to provide a more comprehensive assessment of the performance and reliability of these exposure mixture methods, as well as evaluating the statistical properties of mixture methods based on nonlinear models that may better reflect the attenuated exposure-response functions commonly observed in epidemiological studies.

## Data Availability

This study did not involve human participants, human biological samples, or the analysis of individual-level human data. All data were generated through Monte Carlo simulations, with exposure distribution parameters informed by previously published summary statistics on serum PFAS concentrations.

## Supporting Information

Sensitivity analysis evaluating the performance of exposure mixture methods under equal exposure standard deviations; mathematical proof of the equivalence of likelihood ratio tests using continuous and z-score-standardized exposures; and R code (PDF).

## Acknowledgments

SMB has served as a compensated expert witness for plaintiffs in PFAS litigations.

## Notes

### Competing Interest Statement

The authors have declared no competing interest.

